# Dietary nitrate (beetroot juice) supplementation and inspiratory neuromuscular function in older adults with coronary artery disease

**DOI:** 10.64898/2026.12.04.26369681

**Authors:** Vinicius M. Mariani, Chatchamarn Soonhuae, Stephanie Lapierre-Nguyen, Chad E. Cook, Demetra D. Christou, Eileen M. Handberg, Mohammed Ruzieh, Carl J. Pepine, Leonardo F. Ferreira

**Affiliations:** Department of Orthopaedic Surgery, School of Medicine, Duke University, Durham, NC; Department of Applied Physiology & Kinesiology, University of Florida, Gainesville, FL; Division of Cardiovascular Medicine, University of Florida, Gainesville, FL; Division of Cardiology, Department of Medicine, Northwestern University, Chicago, IL

## Abstract

Older adults have inspiratory muscle weakness that is associated with morbidity in community-dwelling adults and mortality in hospitalized patients. Inorganic nitrate supplementation in the form of beetroot juice (BRJ) is a safe dietary intervention that improves skeletal muscle contractile function in young and older healthy adults, and clinical populations. Inorganic nitrate supplementation also increases inspiratory muscle (diaphragm) peak power in old mice; however, whether these benefits translate to older adults, particularly those prone to diminished nitric oxide (NO) signaling, remains unclear. Therefore, we conducted a randomized crossover placebo-controlled pilot study to test the effect of a 14-day nitrate-rich (NR; 6.4 mmol, twice daily) and nitrate-depleted (ND) BRJ supplementation on inspiratory strength and power in older adults (61-81 years) with coronary artery disease (n = 8) and analyzed the data with a mixed linear model. There was no statistical difference (p > 0.05) between ND- and NR-BRJ for maximum inspiratory pressure (MIP; an estimate of inspiratory strength; p = 0.92), power (p = 0.58) or work (p = 0.45). Therefore, our study suggests that 14 days of dietary nitrate supplementation (12.8 mmol/day) in the form of beetroot juice may be insufficient to modulate inspiratory neuromuscular strength or power in older adults with coronary artery disease (CAD).

## Introduction

Inspiratory muscle weakness is prevalent in the older adults [1–4]. Diminished inspiratory function causes shortness of breath [5], impairs ventilation during exercise [6, 7], and increases the susceptibility to arrhythmias [8, 9]; it also compromises airway clearance, increasing the vulnerability of older individuals to respiratory infections [10–12]. All these complications associated with inspiratory neuromuscular dysfunction may accelerate cardiovascular disease progression, exacerbate morbidity, and decrease quality of life in older adults. Therefore, interventions capable of enhancing inspiratory muscle function have the potential to improve intrinsic capacity and health span.

Dietary nitrate in the form of beetroot juice (BRJ) has emerged as a safe dietary intervention to increase muscle contractile function in older adults [13, 14]. A systemic meta-analysis, including 19 randomized, double-blinded, placebo-controlled and crossover experimental design studies provided robust statistical evidence that acute and short-term BRJ supplementation improves skeletal muscle power output in humans [15]. The improvements in skeletal muscle power output elicited by BRJ supplementation are important because skeletal muscle power is a critical determinant of physical function in older individuals and it declines earlier than strength with aging [16, 17].

Dietary nitrate supplementation with BRJ has the potential to increase inspiratory neuromuscular power. We have previously reported that a 14-day inorganic nitrate supplementation specifically increased diaphragm (inspiratory) muscle maximal rate of isometric force development and power in older mice [18], mimicking the effects seen in mouse limb muscle [19]. However, it is unclear if findings from mouse diaphragm studies and effects of inorganic nitrate supplementation reported in human limb muscles translate to human respiratory muscles. Several studies suggest that effects of dietary nitrate on contractile function are inversely related to levels of nitric oxide signaling, e.g. greater effect in muscles rich in fast vs slow fibers [20, 21]. In humans, aging and coronary artery disease (CAD) are conditions where NO signaling is diminished [22]. Therefore, the purpose of this randomized controlled pilot trial was to investigate whether short-term (14 days) supplementation with nitrate-rich BRJ (NR-BRJ) increases inspiratory (neuromuscular) peak power in older patients with coronary artery disease (CAD).

## Methods

This study is based on data collected during a previously published pilot randomized controlled trial investigating the feasibility, tolerability, and safety of NR-BRJ and nitrate-depleted BRJ (ND-BRJ) supplementation and their vascular effects [23]. The trial including assessments of inspiratory neuromuscular function were conducted at the University of Florida after receiving approval from the University of Florida Institutional Review Board (IRB Protocol #202100040) while inspiratory neuromuscular function data analysis was complete at the University of Florida and Duke University.

### Study participants

Detailed participant recruitment and enrollment criteria have been described previously [23]. Briefly, after providing written informed consent, participants underwent a screening visit, which included a physical exam and medical history review conducted by our study clinician to determine eligibility based on the study inclusion/exclusion criteria (**Figure 1**). Participants included in the study had confirmed diagnosis of CAD defined as ≥50% stenosis in a major epicardial vessel confirmed by angiograph, or prior myocardial infarction, or a history of coronary revascularization. Female participants were postmenopausal (absence of menses for ≥2 years). A total of 8 participants completed the study and participant characteristics are presented in **Table 1**.

**Figure 1.**
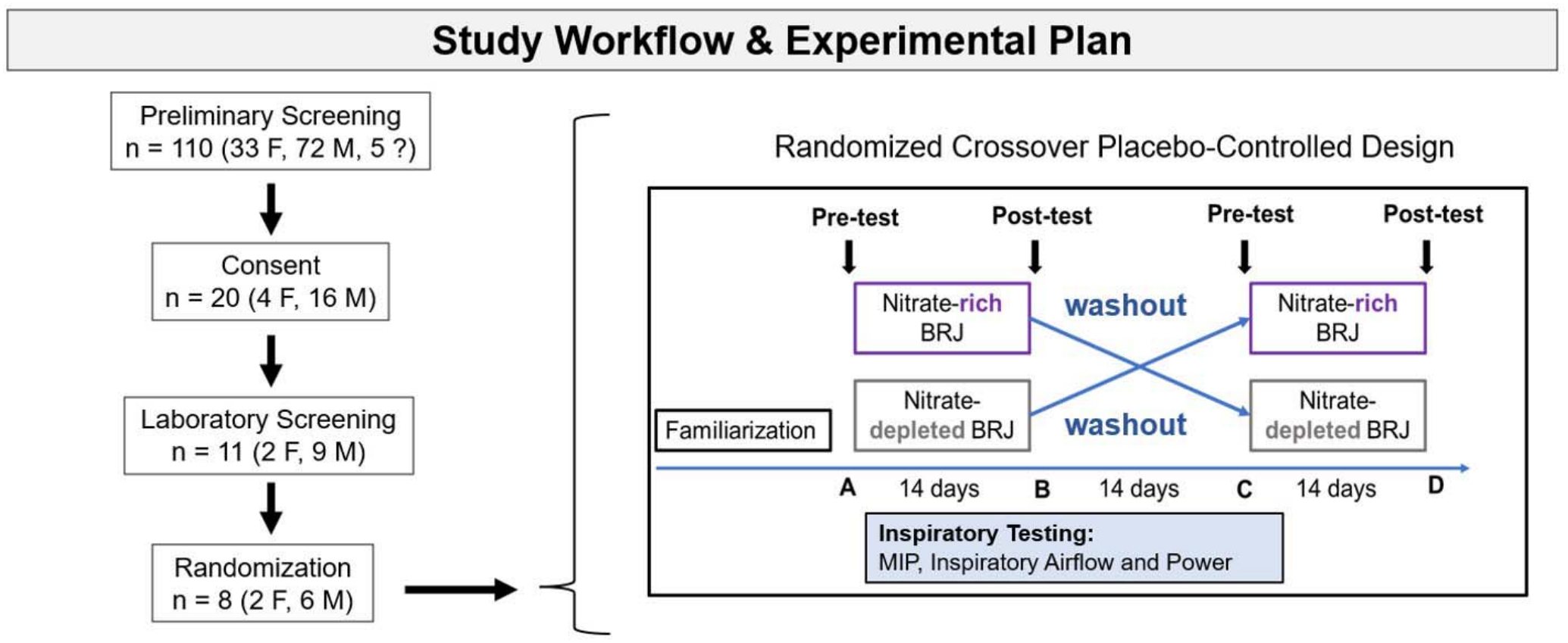
Schematic of study flow and experimental design. Female (F), Male (M), Subject sex not determined (‘?’), Beetroot juice (BRJ) [23].

**Table 1.** Patient Characteristics.

|  | **Mean ± SD or N (%)** |
|---|---|
| Total participants (Females/Males) | 8 (2/6) |
| Age in years | 74 ± 8 |
| Body weight in kg | 86 ± 21 |
| Body mass index in kg·m<sup>-2</sup> | 29.2 ± 5.0 |
| ***Disease diagnosis*** |  |
| Coronary artery disease | 8 (100%) |
| Chronic kidney disease | 1 (13%) |
| Type II diabetes | 2 (25%) |
| Hypertension | 4 (50%) |
| Dyslipidemia | 5 (63%) |
| ***Medication use*** |  |
| α adrenergic blocking agents | 2 (25%) |
| β adrenergic blocking agents | 7 (88%) |
| Angiotensin-converting enzyme inhibitors | 5 (63%) |
| Anti-coagulation agents | 1 (13%) |
| Anti-inflammatory agents | 1 (13%) |
| Cholesterol lowering agents | 8 (100%) |
| Diuretic agents | 2 (25%) |
| Platelet aggregation inhibitors | 8 (100%) |

Data are presented as means and standard deviation (SD) or number of participants (N) and (percentage, %). Table 1 reports data published by our group related to a vascular function arm of the study [23].

### Study design

The study followed a randomized, double-blind, placebo-controlled, cross-over design (**Figure 1**) and detailed description of the intervention and rationale has been published previously [23]. Briefly, participants were randomly assigned to consume either NR-BRJ containing 400 mg (6.4 mmol) of naturally occurring nitrate (experimental arm) or ND-BRJ (placebo arm) twice per day for 14 days. After a washout period of at least 14 days, participants crossed over to the other arm. NR- and ND-BRJ were obtained from Beet-it® Sport (James White Drinks, UK), consistent with previous studies [24, 25].

To maximize compliance and optimal nitrate absorption, we instructed participants to consume the study beverage in the morning between 7 and 10 am and in the afternoon between 3 and 6 pm while on a video call with the research staff. Participants were asked to stop using mouthwash one week prior to and throughout study participation because of its deleterious effects on oral microflora, which are crucial for the conversion of nitrate to nitrite, and nitrite to nitric oxide (NO) [26–28]. They were also asked to maintain their dietary and physical activity habits throughout the study. Inspiratory neuromuscular function tests were performed before and after each treatment arm. Investigators blinded to treatment allocation performed all data processing and statistical analyses.

### Inspiratory neuromuscular function assessment

Participants were asked to adhere to a 12-hour overnight fast (including abstinence from alcohol and caffeine) and refraine from vigorous physical activity for at least 20 hours prior to testing. Inspiratory muscle strength and power were assessed using the POWERbreathe KH2 device (POWERbreathe International Ltd., UK) 15-22 hours after the last dose of NR- or ND-BRJ.

Inspiratory muscle strength was determined by the maximal inspiratory pressure (MIP), following the American Thoracic Society and European Respiratory Society published guidelines [29]. Participants performed a maximal exhalation slowly, aiming to reach residual volume, then placed their mouth around the mouthpiece of the POWERbreathe KH2 device, and inhaled with maximal effort for at least 3 seconds. The peak pressure sustained for 1 second was recorded for each trial, and the maneuver was repeated until 3 values within 5% of each other were obtained (typically 3-5 attempts). The average of the 3 highest values was defined as the participant’s MIP. The highest peak inspiratory pressure attained during the MIP trials was used to establish submaximal loads for evaluating the inspiratory pressure-airflow relationship and calculating inspiratory peak power.

Inspiratory power was calculated using peak inspiratory flow multiplied by the target submaximal pressure loads. Following the procedure described for MIP assessment, participants performed maximal inspiratory efforts against a submaximal resistance equivalent to 15, 35, 55, 70 and 90% of their peak MIP (**Figure 2-A and B**). Inspiratory power was calculated by multiplying the peak inspiratory flow output and the corresponding inspiratory pressure load [30]. Inspiratory work (Power × time) was determined for each load by calculating the area under the curve of the power tracing over time (**Figure 2-C**).

**Figure 2.**
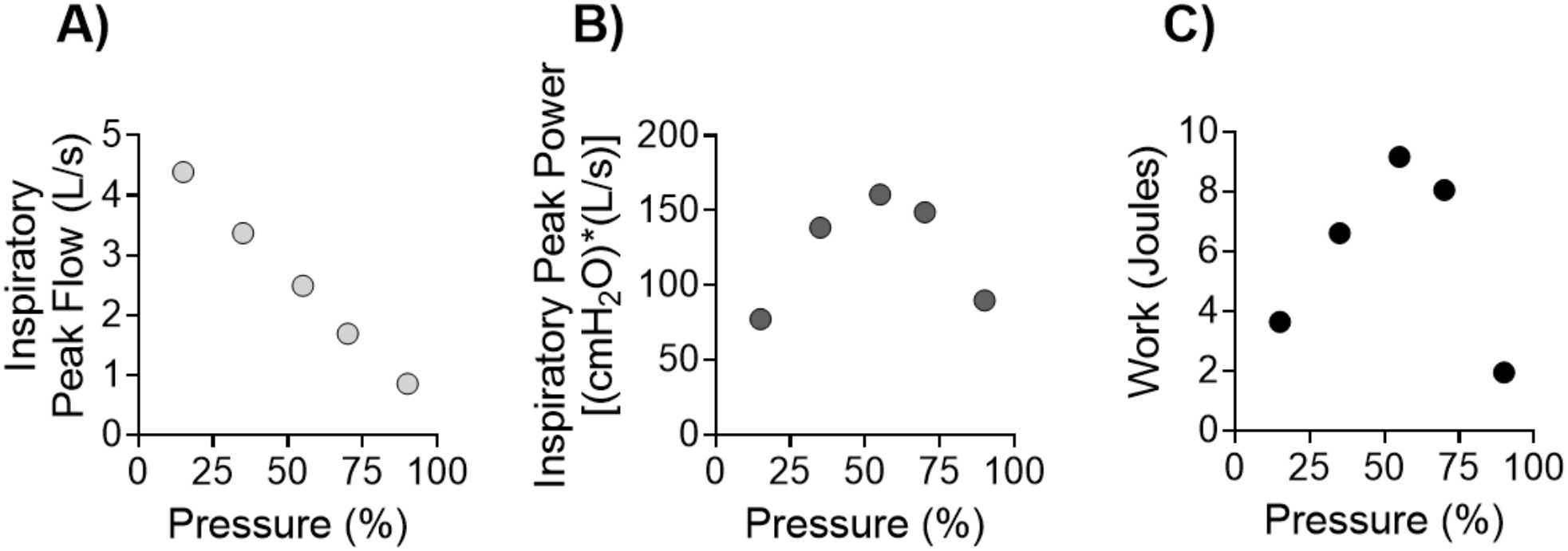
Representative baseline inspiratory pressure-airflow (A) and inspiratory pressure-power (B) relationships, and inspiratory work (C) from an older male adult with coronary artery disease. Inspiratory pressure plotted as percentage (%) of maximum inspiratory pressure (MIP), and power as the product of pressure (cmH_2_O) and peak airflow flow (L/s). Inspiratory work was determined by calculating the area under the curve of power versus time relationship for each load.

### Statistical analysis

Linear mixed-effects models were used to evaluate differences between treatment arms for each outcome. Separate models were analyzed for MIP, and inspiratory peak power and work. Three complementary analyses were conducted for each outcome.

First, post-intervention values were analyzed using the corresponding pre-intervention value and study period as covariates to account for baseline differences and potential period effects. Second, change scores (post-intervention minus pre-intervention) were analyzed with study period included as a covariate. Third, percent change from baseline was analyzed with study period included as a covariate. For each model, treatment arm (ND-BRJ vs. NR-BRJ) was included as the primary fixed effect. Estimated marginal means (EMMs) were calculated for each treatment arm, and between-arm comparisons were summarized as adjusted mean differences with corresponding 95% confidence intervals. Statistical significance was established a priori at a two-sided α level of 0.05. Analyses were performed using SPSS Statistics Software (IBM Corp., Armonk, NY, USA).

## Results

### Inspiratory pressure-airflow and -power relationship

Participants reached higher inspiratory airflows against lower air resistance, and higher inspiratory power outputs against intermediate air resistance. The profile of inspiratory airflow versus pressure followed an inverse linear pattern (**Figs 2A and 3A**), commonly seen in multi-joint muscle testing, that resulted in a parabolic power-pressure relationship (**Figs 2B and 3B)** consistent with previous studies of inspiratory muscles [30, 31]. Peak inspiratory power was observed at 55-70% MIP (**Figure 3B**).

**Figure 3.**
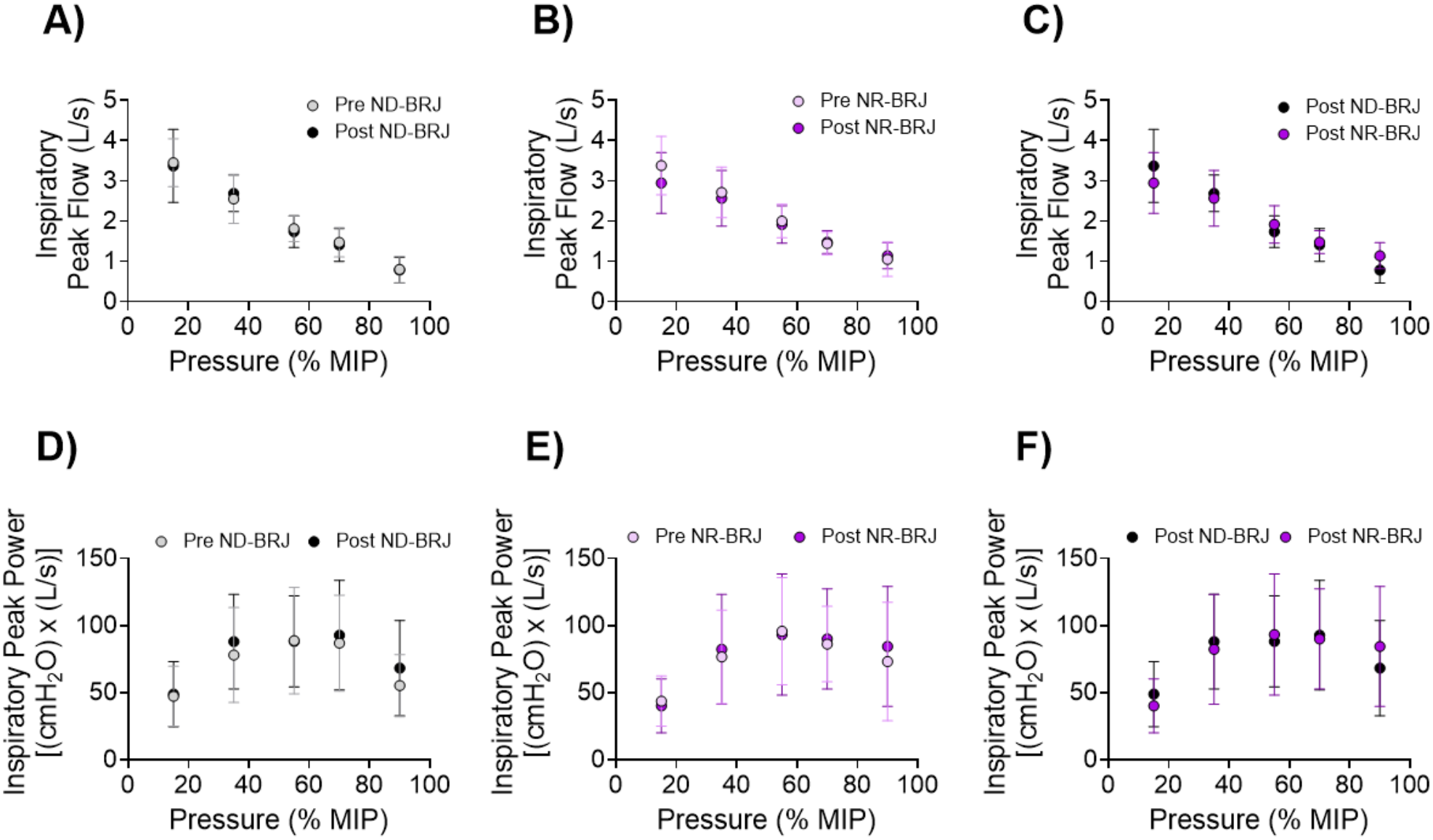
Inspiratory pressure versus airflow (A-C) and power (D-F) relationship pre- and post-nitrate-depleted and nitrate-rich beetroot juice (ND-BRJ and NR-BRJ, respectively) supplementation in older adults with coronary artery disease. Inspiratory pressure plotted as percentage (%) of maximum inspiratory pressure (MIP), and power as the product of pressure (cmH_2_O) and peak airflow flow (L/s). Data are reported as means and standard deviation.

#### MIP

There was no significant difference in MIP (cmH_2_O) pre and post ND-BRJ or NR-BRJ, p = 0.79 and p = 0.90, respectively (**Table 2** and **Figure 4A-B**). Our analysis also revealed no difference in MIP post ND-BRJ versus post NR-BRJ (p = 0.92) or MIP percentage (%) change (p = 0.14) between treatment arms (**Figure 4C-D**). A learning effect was registered in our dataset: participants demonstrated higher MIP values during the second arm of the study compared with measurements obtained in the first arm, regardless of treatment type (NR-BRJ or ND-BRJ).

**Figure 4.**
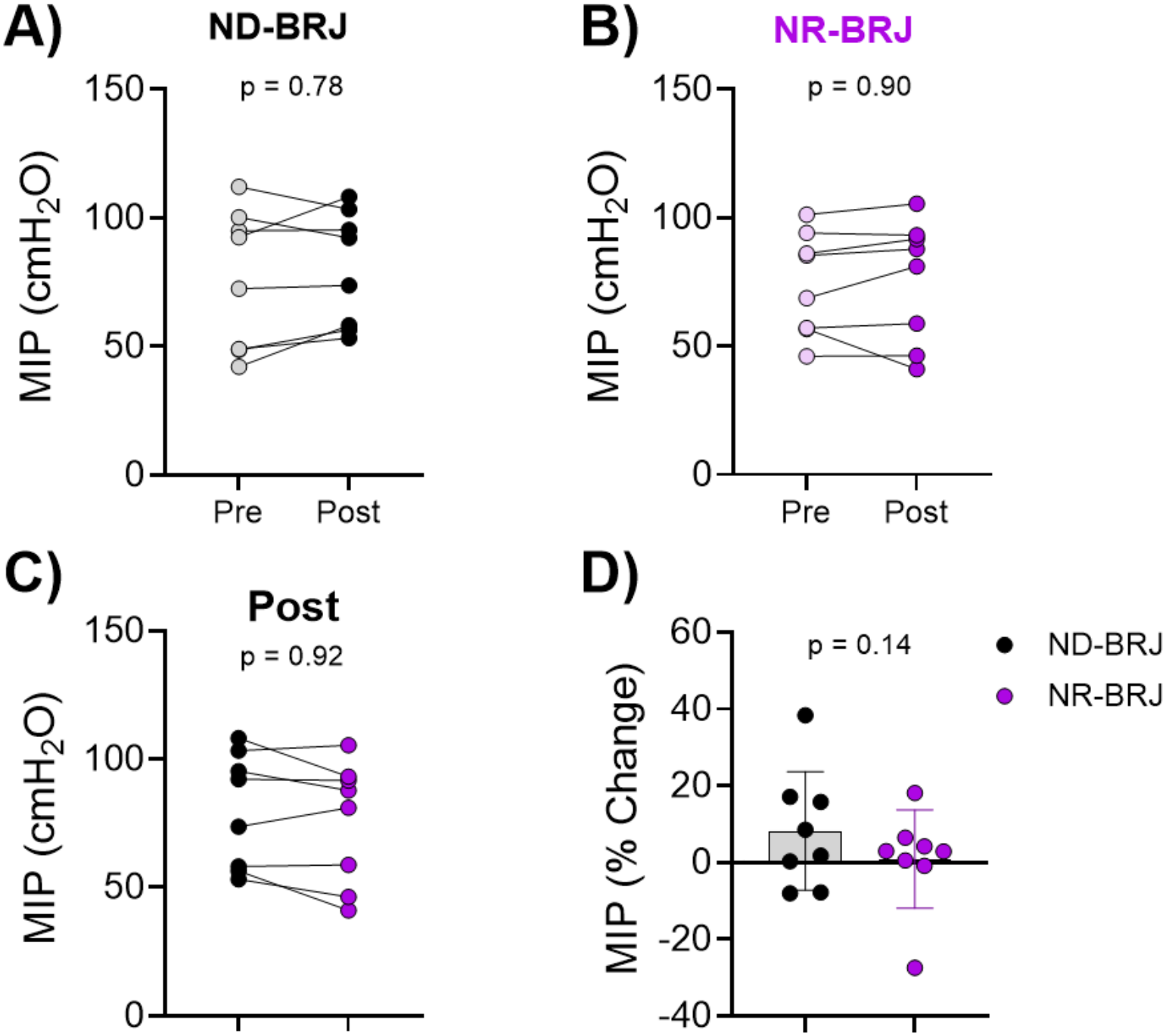
Maximum inspiratory pressure (MIP) in response to nitrate-depleted (ND) and nitrate-rich (NR) beetroot juice (BRJ) supplementation in older adults with coronary artery disease. No differences between MIP pre versus post ND-BRJ (A) or pre versus post NR-BRJ (B), or post ND-BRJ versus post NR-BRJ (C), or MIP % change between treatment arms (D). Data are reported as means and standard deviation. No statistical significance (p < 0.05) was found during comparison analyses.

**Table 2.** Estimated Marginal Means and Mean Differences for MIP Values.

|  | **ND-BRJ (B)<br>(95% CI)** | **NR-BRJ<br>(95% CI)** | **Between-arm difference<br>(95% CI)** | **P value** |
|---|---|---|---|---|
| Post only | 77.7<br>(73.7, 81.8) | 78<br>(73.94, 82.04) | 0.27<br>(-5.58, 6.12) | 0.92 |
| Absolute change | 4.80<br>(-0.92, 10.52) | 0.06<br>(-5.66, 5.77) | -4.74<br>(-12.96, 3.48) | 0.24 |
| % change | 9.82<br>(-0.36, 19.99) | -0.71<br>(-10.89, 9.47) | -10.53<br>(-25.15, 4.09) | 0.14 |

Post only MIP values are adjusted by baseline MIP as covariate. All analyses control for period effects. Nitrate-rich beetroot juice (NR-BRJ; A), Nitrate-depleted beetroot juice (ND-BRJ; B). Between-arm difference was calculated as NR-BRJ minus ND-BRJ. Data are mean and 95% confidence intervals (CI).

### Inspiratory Peak Power

There was no significant difference in inspiratory peak power (cmH_2_O x L/s) pre and post ND-BRJ or NR-BRJ, p = 0.97 and p = 0.89, respectively (**Table 3** and **Figure 5A-B**), between ND-BRJ versus NR-BRJ post-intervention (p = 0.58), or % change (p = 0.29) in inspiratory peak power between treatment arms (**Figure 5C-D**).

**Figure 5.**
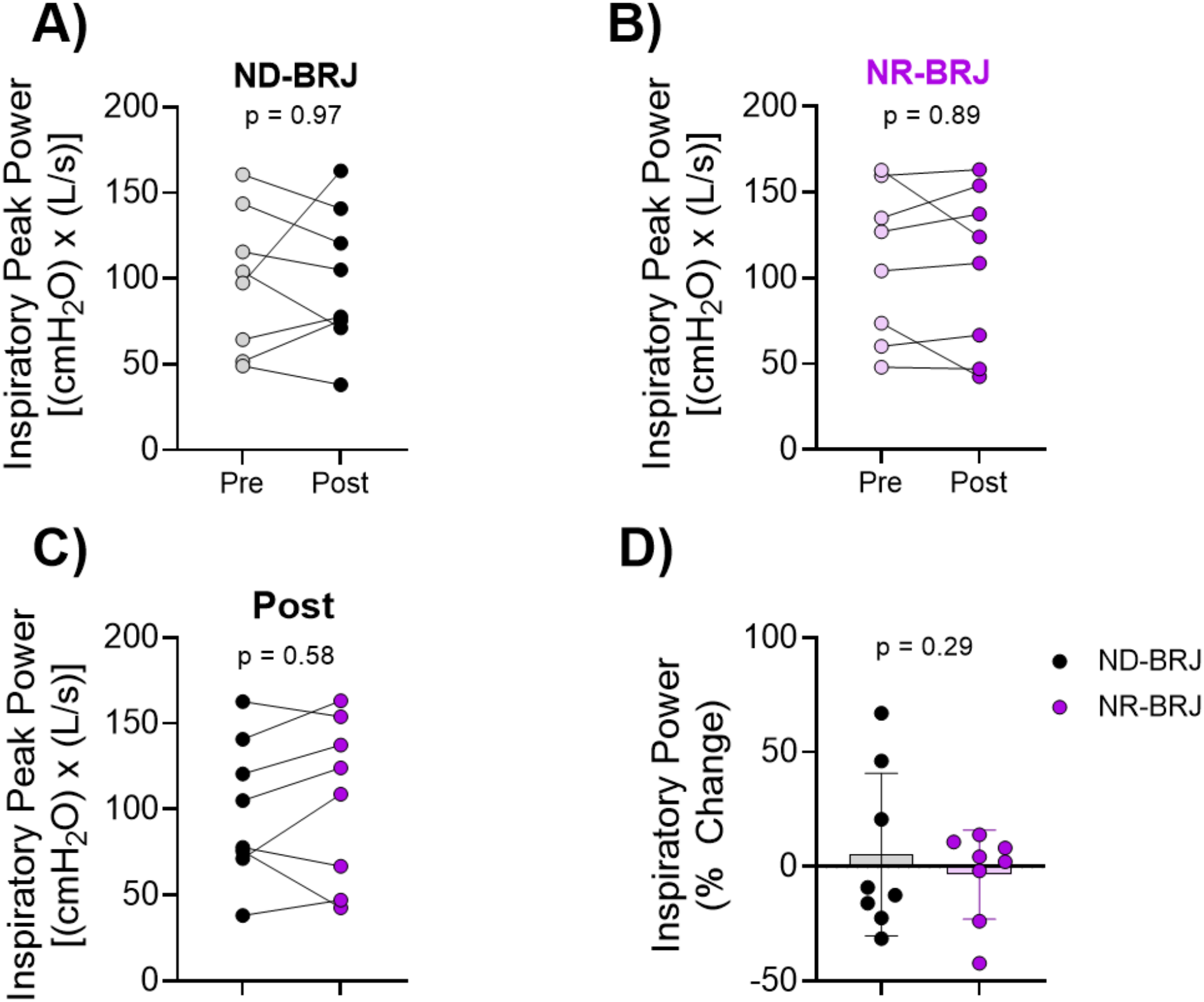
Inspiratory peak power in response to nitrate-depleted (ND) and nitrate-rich (NR) beetroot juice (BRJ) supplementation in older adults with coronary artery disease. No differences between peak power pre- and post-ND-BRJ (A) or pre- and post-NR-BRJ (B), or post-ND-BRJ versus post-NR-BRJ (C), or peak power % change between treatment arms (D). Data are reported as means and standard deviation. No statistical significance (p < 0.05) was found during comparison analyses.

**Table 3.** Estimated Marginal Means and Mean Differences for Peak Power.

|  | **ND-BRJ<br>(95% CI)** | **NR-BRJ<br>(95% CI)** | **Between-arm difference<br>(95% CI)** | **P value** |
|---|---|---|---|---|
| Post only | 106.0<br>(85.72, 126.34) | 98.4<br>(78.11, 118.73) | -7.61<br>(-36.949, 21.727) | .58 |
| Absolute change | 3.32<br>(-16.51, 23.15) | -6.03<br>(-25.86, 13.81) | -9.35<br>(-37.84, 19.15) | .49 |
| % change | 8.47<br>(-12.07, 29.00) | -6.70<br>(-27.23, 13.84) | -15.16<br>(-44.67, 14.35) | .29 |

Post peak power values are adjusted for baseline values as covariate. All analyses control for period effects. Nitrate-rich beetroot juice (NR-BRJ; A), Nitrate-depleted beetroot juice (ND-BRJ; B). Between-arm difference was calculated as NR-BRJ minus ND-BRJ. Data are mean and 95% confidence intervals (CI).

### Inspiratory Work

There was no significant difference in inspiratory work pre and post ND-BRJ or NR-BRJ, p = 0.71 and p = 0.20, respectively (**Table 4** and **Figure 6A-B)**. Similarly, there was no significant difference in inspiratory work in ND-BRJ versus NR-BRJ post-intervention (p = 0.45) or % change (p =0.48) in inspiratory peak power between treatment arms (**Figure 6C-D**).

**Figure 6.**
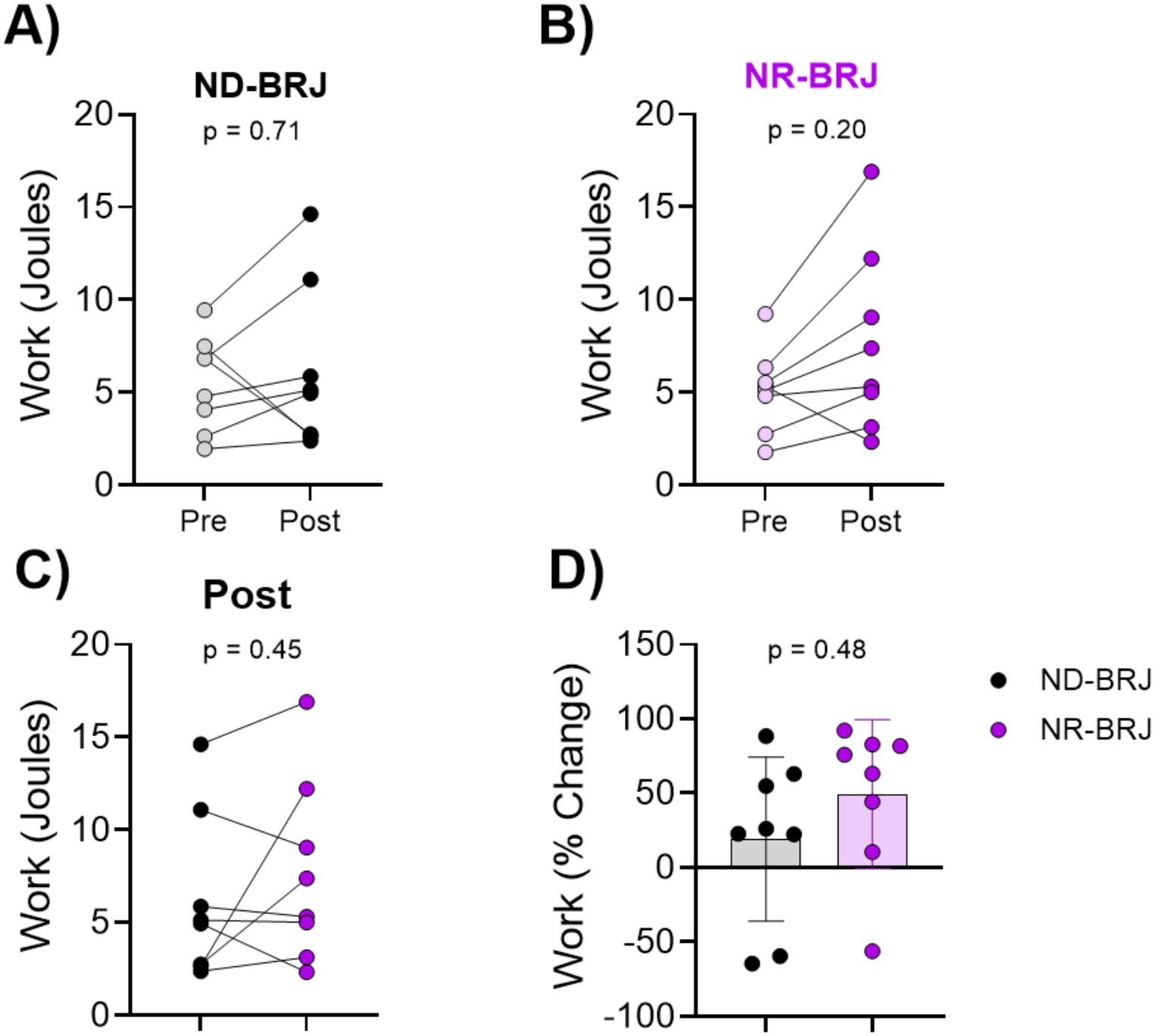
Peak inspiratory work in response to nitrate-depleted (ND) and nitrate-rich (NR) beetroot juice (BRJ) supplementation in older adults with coronary artery disease. No differences between work pre and post ND-BRJ (A) or pre and post NR-BRJ (B), or post ND-BRJ versus post NR-BRJ (C), or work percentage (%) change between treatment arms. Data are reported as means and standard deviation (D). No statistical significance (p < 0.05) was found during comparison analyses.

**Table 4.** Estimated Marginal Means and Mean Differences for Inspiratory Work Values.

|  | **ND-BRJ<br>(95% CI)** | **NR-BRJ<br>(95% CI)** | **Between-arm difference<br>(95% CI)** | **P value** |
|---|---|---|---|---|
| Post only | 64,353<br>(39,551, 89,155) | 77,035<br>(52,224, 101,837) | 12,682<br>(-22,972, 48,337) | .45 |
| Absolute change | 10,696<br>(-14,613, 36,004) | 22,358<br>(-2,950, 47,666) | 11,662<br>(-24,702, 48,026) | .50 |
| % change | 25.3<br>(-12.09, 62.63) | 43.3<br>(5.92, 80.64) | 18.0<br>(-35.67, 71.69) | .48 |

Post only values include covariate baseline control of work values. All analyses control for period effects. Nitrate-rich beetroot juice (NR-BRJ; A), Nitrate-depleted beetroot juice (ND-BRJ; B). Between-arm difference was calculated as NR-BRJ minus ND-BRJ. Data are mean and 95% confidence intervals (CI).

## Discussion

In the current pilot trial, we investigated whether 14 days of dietary nitrate supplementation would increase inspiratory strength and power of older adults with CAD. Our findings do not support the hypothesis.

MIP provides insights into maximal voluntary isometric inspiratory strength. Older individuals and patients with CAD have decreased MIP [2–4], indicating inspiratory muscle weakness. Short-term dietary nitrate supplementation did not increase MIP in older adults with CAD (**Figure 4**). These findings align with previous reports in humans and rodents showing no improvements in muscle strength with dietary nitrate [13, 32]. For example, dietary nitrate in the form of BRJ increased muscle velocity and power but not maximal strength in patients with heart failure [13] or recreationally active and trained healthy males [32]. Our group has previously shown in old mice that 14 days of inorganic nitrate supplementation improved isolated diaphragm power measured *ex vivo* but did not change maximum isometric force (strength) [18]. Therefore, our MIP data is consistent with previous reports and indicate that dietary nitrate does not appear to increase inspiratory muscle strength in older adults with CAD.

Despite the relevance and ease to assess MIP in the clinical setting, inspiratory muscles contract against submaximal loads for breathing and expulsive behaviors (e.g., coughing and sneezing). To obtain a more comprehensive and physiologically relevant assessment of overall inspiratory neuromuscular function, we measured inspiratory airflow, power, and work across a range of submaximal loads. The pressure-airflow relationship of inspiratory muscles follows the same principle of the well-established force-velocity relationship of limb skeletal muscle during multi-joint movements (**Figure 1 and 2**) [33–36] and our data reproduces the profile observed by others [30, 37]. The measurement of airflow against submaximal inspiratory loads allows for calculation of inspiratory power. Dynamic inspiratory efforts eliciting rapid contractions are critical for breathing during high-intensity exercise and the inspiratory phase of expulsive behaviors such as coughing and sneezing [38, 39], which are important for airway clearance. Thus, approaches aiming to increase inspiratory power have the potential to enhance intrinsic capacity and health span in older individuals.

In contrast to findings in limb muscles, NR-BRJ did not improve peak inspiratory power or work in older adults with CAD in the current study (**Figure 5**). Several lines of evidence support improvements in limb skeletal muscle power after acute and short-term (6 days) dietary nitrate supplementation [13, 15, 32], including a meta-analysis by Coggan et al. (2021) [15]. In Coggan et al. (2015), patients with heart failure received a single dose of 11.2 mmol of inorganic nitrate 2 hours prior to muscle function assessment with an isokinetic dynamometer [13]. In Jonvik et al. (2021), healthy male adults received ∼16 mmol of inorganic nitrate per day for 6 days, with the last dose being 3 hours prior to the assessment of countermovement jump and upper leg strength and power [32]. In our study, inspiratory function was assessed 15-22 hours after the last dose of BRJ, allowing us to distinguish chronic adaptations from acute responses. It is possible that the benefits of dietary nitrate are observed only in limb skeletal muscles. Differences in BRJ dose and timing of assessments relative to last dose between previous studies and the current study could be contributing to the lack of effect of NR-BRJ on inspiratory neuromuscular power observed in our study. Alternatively, the human diaphragm may not exhibit improved function during a single contraction in response to inorganic nitrate, or it may require a longer period of supplementation.

Coggan et al. (2018) demonstrated that improvements in limb muscle power in response to NR-BRJ depended on the magnitude of plasma nitrite increases. In their study, plasma nitrite served both as a marker for NO bioavailability and as an index of individual responsiveness to the intervention [40]. In that study, participants were classified as ‘low-responders’ or ‘high-responders’ according to the magnitude of plasma nitrite change following supplementation [40]. Based on these observations and the evidence of elevated or normal plasma levels of nitrate and nitrite in acute and chronic CAD [41, 42], it is possible that the response to dietary nitrate of our study participants was sufficient to only improve endothelial response. To our knowledge, this is the first study investigating the translation of inspiratory muscle outcomes of dietary nitrate supplementation in rodents to humans using short-term NR-BRJ. The dosage of dietary nitrate and duration of supplementation was based on previous studies showing improvements in limb muscle power in humans [15]. However, the findings from the Coggan et al. (2021) meta-analysis suggest that compared to short-term inorganic nitrate interventions, acute interventions lead to greater increases in muscle power [15]. In our study, inspiratory function was assessed 15-22 hours after the last dose of BRJ, which minimized the potential for acute supplementation effects and better mirrored studies conducted in mouse diaphragm. Acute effects (2-3 hours), higher dosage, or longer interventions may be required to improve inspiratory neuromuscular function in older adults with CAD. However, we cannot discard that the actively contracting human diaphragm is unresponsive to dietary nitrate interventions.

Human inspiratory muscles may have diminished response to nitrate/nitrite supplementation compared to mouse diaphragm [18] due to higher expression of type I slow-oxidative fibers. The human diaphragm is composed of ∼60-70% type I slow and ∼30-40% type II fast fibers [43–45], while mouse diaphragm muscles are composed of ∼10% type I and ∼90% type II fast fibers [46, 47]. Previous lines of evidence support that skeletal muscle response to inorganic nitrate supplementation is dependent on fiber type composition [20, 21, 48]. Type II fast fibers have less myoglobin and lower capillary density than type I slow oxidative fibers [49, 50], which results in a lower partial pressure of oxygen (PO_2_) and tissue oxygenation during contractions. Environments with lower PO_2_ facilitate the conversion of nitrite to NO [51–53], increasing NO bioavailability and potentiating the main mechanism that is presumably linked to increased function in response to inorganic nitrate supplementation.

Additionally, a previous study has shown that inorganic nitrate increases microvasculature PO_2_ in limb muscle composed primarily by type II fibers, while the increase in PO_2_ in muscle composed primarily by type I fibers was not significant [21]. The diaphragm has a higher microvascular PO_2_ than its less oxidative counterparts [54] . Therefore, a higher proportion of type I fibers and PO_2_ in the human diaphragm may contribute to the inability of inorganic nitrate supplementation to systematically increase inspiratory neuromuscular power in the current study.

Chronic inspiratory muscle activity with breathing may also contribute to the lack of inspiratory muscle response to inorganic nitrate supplementation. Data from studies investigating dietary nitrate supplementation in elite athletes support this view [55]. For example, in elite athletes engaged in chronic, intense physical activity their muscles are less responsive to BRJ supplementation [55–58]. Importantly, the amount, intensity and type of exercise, as well as the specific skeletal muscle investigated, may all play a role, as studies on recreational resistance-trained athletes show small but significant improvements in muscle velocity and power during bench press after acute BRJ supplementation [59]. Still, chronic inspiratory muscle activity may confer training-like adaptations that lower the response to inorganic nitrate. Interestingly, our findings and observations from the literature raise the intriguing possibility that dietary nitrate supplementation may be beneficial for inspiratory muscle function in individuals who experience ventilator-induced diaphragm dysfunction with prolonged mechanical ventilation. Mechanical ventilation leads to respiratory muscle inactivity that lowers diaphragm muscle blood flow, PO_2_, and contractile function [60, 61] . Thus, mechanical ventilation might converge the necessary factors for dietary nitrate to elicit functional benefits to the human diaphragm.

### Limitations

Sample size (n = 8) is the main limitation of the current pilot trial. However, the cross-over study design improves rigor and confidence despite the relatively small sample size. Additionally, despite our efforts to minimize the possibility of a learning effect using a familiarization session, standardized instructional video, and real time feedback during each visit, performance gains across periods persisted. Thus, we modeled study period as a fixed effect in the linear mixed effects analyses. It is plausible that the combination of a relatively small sample size and the observed learning-effect on MIP acted as confounding factors to detect statistical differences with dietary nitrate on inspiratory neuromuscular function. However, there was no learning effect on peak power, the main variable of interest, which strengthens our observations.

We did not track food intake by our participants and inorganic nitrate from regular food sources such as dark green leafy vegetables (e.g. kale and spinach) [58] could have masked potential benefits of BRJ supplementation. We asked patients to maintain their dietary habits to limit the influence of additional food sources on their response to the intervention. If a participant was already consuming a high-nitrate diet before the study, their response to nitrate supplementation could have been attenuated [38]. Although our design has a mechanistic shortcoming, the small cohort of our study is a sample of the population of older adults with CAD and our approach enhances ecological validity.

## Conclusion

This study suggests that two weeks of dietary nitrate supplementation in the form of BRJ does not improve inspiratory neuromuscular power in older adults with CAD. The benefits of inorganic nitrate supplementation on contractile function may be specific to limb muscles in humans or depend on fiber type composition, blood flow and PO_2_, or muscle activity patterns. Our findings are specific to the administered dose, supplementation duration, primary endpoints (MIP and power), and clinical population studied. However, we cannot rule out that a longer supplementation duration, acute and higher doses, or assessments of inspiratory muscle endurance and ventilatory responses to exercise might yield different outcomes.

## Data Availability

All data produced in the present study are available upon reasonable request to the authors.

